## Supplementary Notes 1 to 6 and Supplementary Figures S1 and S2 for "Domain-Matched Structural Templates and Cross-Model Splicing Audits Resolve Pitfalls in *DMD* Variant Triage Across a 6.73-Million-SNV Atlas"


**Authors:** Sebahattin Cirak, MD[1,2,3] (ORCID: 0009-0001-1011-2618), Uğur Akpulat, PhD[4] (ORCID: 0000-0001-8126-8209), Özkan Özdemir, PhD[5,3] (ORCID: 0000-0002-2647-6416), Daniel Bamborschke, MD[6,3] (ORCID: 0000-0002-9868-0184), Uluç Yiş, MD[7] (ORCID: 0000-0001-8355-1411), Slavica Ostojić, MD, PhD[8,9] (ORCID: 0000-0002-8979-0445), Holger Thiele, MD[10,11] (ORCID: 0000-0003-4495-4597), and Susanne Motameny, PhD[10,11] (ORCID: 0000-0003-1186-1108)



**Funding:** German Federal Ministry of Education and Research (BMBF), grant 01GL2407A, German Center for Child and Adolescent Health (DZKJ), Partner Site Ulm. Additional support came from the Deutsche Forschungsgemeinschaft (DFG) Emmy Noether Programme (CI 218/1-1), sequencing grant CI 218/5-1 (SC), and West German Genome Center (WGGC, project number 407493903).



**Licensing:** Source code under MIT License; original derived atlas outputs, REVEL-free structured open web portal, 19-sheet open workbook (Tables 1-3 and S1-S16), REVEL-free UCSC Track Hub (ucsc_v4_16/), all eight figures, and documentation under CC-BY-NC-4.0. Primary gnomAD v4.1 exome/genome allele frequencies under CC0 1.0; Illumina SpliceAI models and CLI cache under CC BY-NC 4.0 (Table S16).


**Abbreviations:** ABD1, actin-binding domain 1; ACMG/AMP, American College of Medical Genetics and Genomics and Association for Molecular Pathology; AF, allele frequency; AUC, area under the receiver operating characteristic curve; B/LB, benign or likely benign; BAC, bacterial artificial chromosome; BMD, Becker muscular dystrophy; BP4/PP3/PP4/PM2/PM4/PVS1, ACMG/AMP evidence codes; CA-CTCF, chromatin-accessible CTCF-bound element; cCRE, candidate cis-regulatory element; CDS, coding sequence; CH1/CH2, calponin homology domains 1 and 2; CI, confidence interval; CK, creatine kinase; CLI, command-line interface; CNV, copy-number variant; cryo-EM, cryogenic electron microscopy; DLPFC, dorsolateral prefrontal cortex; DMD, Duchenne muscular dystrophy; Dp427m, full-length skeletal-muscle dystrophin isoform; fVUS/cVUS, functional/clinical variant of uncertain significance; HGVS, Human Genome Variation Society; LLR, log-likelihood ratio; lncRNA, long non-coding RNA; LOJO, leave-one-junction-out; LOVD, Leiden Open Variation Database; LUMC, Leiden University Medical Center; MANE, Matched Annotation from NCBI and EMBL-EBI; MDE, minimum detectable effect; MSA, multiple sequence alignment; MWU, Mann-Whitney U; P/LP, pathogenic or likely pathogenic; PDB, Protein Data Bank; pLDDT, predicted Local Distance Difference Test; PLS, promoter-like signature; QC, quality control; RMSD, root-mean-square deviation; SASA, solvent-accessible surface area; SD, standard deviation; SNV, single-nucleotide variant; SR, spectrin repeat; TAD, topologically associating domain; TF, transcription factor; VUS, variant of uncertain significance; WES/WGS, whole-exome / whole-genome sequencing; WT, wild-type; WW-EF, tryptophan-tryptophan and EF-hand domain; ZZ, zinc-finger domain.

---

#### Supplementary Note 1: Study Design, Single-Investigator Blinding, and Protocol Amendments

All structural calculations, sequence annotations, benchmark label curation, and statistical evaluations were performed by one investigator, SC. SHA-256 checksums recorded intermediate outputs before integrated evaluation. Because the same investigator accessed the data, this procedure did not provide independent blinding. Table S11 logs the exact timestamps for all five protocol amendments and post-hoc resource expansions summarized below:

1. **Relaxed-flank quality-control sensitivity, Amendment 1 (Table S11):** Specified after structural QC completion and before integrated evaluation. Primary coverage of 102 of 134 junctions, or 76.1%, fell below 80% on flexible wild-type Exon 44 flanks. Relaxed-flank QC rescued six junctions overall to 108 of 134, or 80.6%, including five flexible Exon 44 flanks. Among 20 clinical junctions, this amendment rescued four deletions, namely delEx45-46, delEx45-48, delEx45-49, and delEx45-53, carrying 25 BMD patients and 1 DMD patient.
2. **Model A hybrid-length indicator correction, Amendment 2 (Table S11):** Applied immediately after initial integrated evaluation to repair a category-label mismatch. That mismatch had zeroed the derived 94 to 124 amino-acid hybrid-length indicator across 7 of 10 primary and 10 of 14 relaxed-flank junctions.
3. **Parsimonious two-feature deletion sensitivity, Amendment 3 (Table S11):** Added to evaluate low-dimensional baselines after observing small-sample overfitting of 11-to-19-feature regression models on 10 primary junction clusters.
4. **Categorical zinc-ligand loss decomposition, Amendment 4 (Table S11):**

Evaluated all six strict and eight broad non-splicing benchmark-positive zinc-coordinating cysteine alleles across ClinVar and LOVD. Pairs were decomposed into within-template vs. cross-template subsets with residue-clustered bootstrap intervals.

**5. Post-hoc atlas, splicing, within-template benchmarking, CLI, and clinical extensions, Amendment 5 (Table S11):**

Built the 6,725,799-SNV saturation atlas and added 24,451 ESM1b scores covering 24,442 missense and 9 start-loss SNVs. ClinVar plus LOVD 5-PDB benchmarking was expanded with within-template CIs, matched 90-allele contrasts, same-provenance controls, per-template breakdowns, equal-template macro-averages, exact tie-aware average precision, and 11-control leave-one-out analyses. Splicing and deletion updates added 236-variant SpliceAI and Pangolin comparisons with Waldrop subsets in Tables 2 and S6 plus complete LOJO exports in Table S12. Companion resources added the REVEL-free UCSC Track Hub and web portal, the locally executable triage CLI, MIT LOVD and REVEL fetchers, automated local verification, the five-seed delEx44-45 reproducibility table, and the retrospective clinical case series. The supplementary workbook also documents exploratory checks of CLI routing (Table S2), leave-one-template-out shifts (Table S3), and per-junction paired prediction losses (Tables 3 and S12).

#### Supplementary Note 2: Expanded ClinVar and LOVD Missense Benchmark, Provenance Controls, and Per-Template Stratification

##### *Main Strict-98 Cohort, Exact Attrition, Provenance Controls, and Sensitivity Cohorts (Table 1, Table S2, Table S4, and Table S5)*

The initial 77-allele benchmark in Table S1 included all non-conflicting $\geq 1$-star ClinVar missense SNVs from 2026-11-22 across four dystrophin modules. These modules cover ABD1 9D58, unmodeled rod R16-17, WW-EF-ZZ 1EG4 and 8YT8, and rod repeats 3UUN and 9EC1. Excluding splice-positive c.1310C>G and construct-masked p.Arg2937Gln from Narrow-49 defined human-reference Narrow-47 with 8 P/LP and 39 B/LB alleles, yielding 55 within-PDB pairs in 9D58 and 6 in 8YT8. Across Narrow-47, apo ThermoMPNN reached within-PDB concordance 0.984 ahead of ESM1b at 0.967, REVEL at 0.951, and binary gnomAD absence at 0.836 with tie-aware average precision 0.5714 (Table S4).

To evaluate frequency-independent ranking on a larger cohort, 41,895 Leiden LOVD v3 *DMD* records were queried via public REST API on 2026-12-04. Records mapped to NM_004006.3 across five masked benchmark PDBs, 9D58, 3UUN, 9EC1, 1EG4, and 8YT8, plus 1DXX. Public unauthenticated LOVD REST endpoints return variant-level summary fields Variant/DBID, Times_reported, effect_reported, and effect_concluded, without individual patient identifiers, phenotypes, or co-occurring second *DMD* variants. Across 487 matching records covering 272 unique missense SNVs, LOVD leaves effect_concluded unassigned uniformly, so consensus polarity was derived from effect_reported. For LOVD-only alleles, P/LP and B/LB denote operational benchmark categories derived from reported-effect consensus, distinct from formal ACMG/AMP clinical classifications. Of those 272 unique LOVD missense SNVs, 131 lacked both a directional LOVD consensus and a ClinVar P/LP, B/LB, or conflicting label (124 reported only as unknown and 7 with mixed opposite-direction entries) and were excluded before Table S2. The remaining 141 LOVD SNVs comprised 89 without a directional or conflicting ClinVar class (55 absent from ClinVar and 34 ClinVar VUS) plus 52 overlapping ClinVar P/LP (13), B/LB (18), or conflicting (21) records. Adding 23 ClinVar-only alleles absent from LOVD (2 P/LP and 21 B/LB) yielded the 164 merged alleles in Table S2, comprising 162 on the five benchmark PDBs plus two ClinVar-conflicting alleles on 1DXX. Excluding p.Leu341Gln, 21 conflicting ClinVar alleles including both 1DXX rows, and nine OpenSpliceAI $\geq 0.20$ alleles left Broad-133 with 81 P/LP and 52 B/LB alleles. Removing 35 broad-only LOVD entries yielded Strict-98 with 53 P/LP and 45 B/LB alleles, including 42 P/LP and 7 B/LB from LOVD reported-effect alone (Table 1).

Because 9EC1 carries eight B/LB controls and zero P/LP alleles, it contributes to the 2,385 pooled Strict-98 pairs but zero of the 501 within-template pairs. Repeating both comparisons on the matched 90-allele subset excluding 9EC1 showed pooled apo ThermoMPNN minus ESM1b of $-0.0627$, or 0.8389 vs. 0.9016 across 1,961 pairs. Within identical structures on those same 90 alleles, ThermoMPNN minus ESM1b shifted to $+0.0519$, or 0.9401 vs. 0.8882 across 501 pairs. The difference-in-differences shift was $+0.1146$ with a 20,000-draw residue-clustered 95% CI of $+0.0357$ to $+0.2006$ ($p = 0.0054$; five-test Holm $p = 0.0250$; Table S3). The within-template ThermoMPNN minus ESM1b interval itself spanned $-0.0350$ to $+0.1566$ ($p = 0.270$). Normalizing apo $\Delta\Delta G$ to within-template percentiles left pooled AUC at 0.8390 on Strict-98 and 0.8383 vs. ESM1b 0.9016 on the matched 90 alleles (gap $-0.0632$), confirming template composition over raw scale units. On 501 within-template pairs, continuous gnomAD allele-frequency (0.7764) and hemizygote-count (0.7824) baselines matched binary gnomAD absence (0.7754) below apo ThermoMPNN (0.9401). Across within-template pairs, 357 of 501 crossed LOVD-only vs. ClinVar-evidenced provenance, so a binary LOVD-only indicator reached 0.8283 concordance from sample composition alone. Restricting pairs to identical template and provenance retained 59 active alleles across 144 pairs, including 129 in 9D58. On those 144 pairs, apo ThermoMPNN scored 0.9167 vs. ESM1b at 0.8611 ($\Delta = +0.0556$, 95% CI $-0.1234$ to $+0.2781$, $p = 0.653$; Tables S3 and S4). Corresponding 144-pair concordances reached 0.9861 for AlphaMissense, 0.6979 for binary gnomAD absence, 0.6944 for continuous gnomAD frequency, and 0.6910 for hemizygote count. In an exploratory leave-one-template-out check on the matched 90 alleles (Table S3), shifts computed before rounding were $+0.1134$ without 1EG4, $+0.0933$ without 3UUN, $+0.0109$ without 8YT8, and $+0.3847$

without 9D58. Only omitting 8YT8 removed the reversal, leaving 72 alleles where apo ThermoMPNN exceeded ESM1b both pooled (0.9344 vs. 0.9112, $\Delta = +0.0232$ across 1,295 pairs) and within templates (0.9424 vs. 0.9083, $\Delta = +0.0341$ across 469 pairs).

In missense bootstrap CIs (seed 2026), stratified draws preserve all templates, whereas residue-clustered draws drop single-class templates at rates of approximately 35% for 3UUN, 11% for 8YT8, and 3% for 1EG4. Exploratory Holm-Bonferroni sensitivity adjustment spanned all five primary contrasts. Both structural contrasts remained significant at Holm $p = 0.0250$ (within-template ThermoMPNN vs. gnomAD $p = 0.0050$; matched-90 shift $p = 0.0054$). Adjusted values were 0.0938 for Waldrop exact McNemar ($p = 0.03125$), 0.5404 for within-template ThermoMPNN vs. ESM1b ($p = 0.2702$), and 0.5508 for primary deletion $\Delta$Brier ($p = 0.5508$).

Table S4 consolidates all sensitivity cohorts with informative template breakdowns and exact tie-aware average precision. Table S5 provides the 11-control leave-one-out sensitivity analysis on Strict-62, covering 51 P/LP and 11 B/LB alleles lacking matched gnomAD v4.1 coding records across 196 within-PDB pairs. In Strict-62, five of 11 negative controls rely on a single LOVD report and two carry ClinVar VUS entries: p.Leu3218Val at $\Delta\Delta G$ +2.20 kcal/mol and p.Ile232Phe at +1.81 kcal/mol. Single-control exclusion spans pooled AUCs of 0.8137 to 0.8686 and within-PDB concordances of 0.9329 to 0.9756 for apo ThermoMPNN vs. 0.9118 to 0.9745 pooled for ESM1b (Table S5).

Filtering both benchmark-positive and benchmark-negative arms symmetrically on Strict-62 drops 1EG4 and 8YT8 to zero pairs, leaving only 9D58 at 97.1% to 98.4% of pairs and 2 pairs in 3UUN (Table S4). Removing all ClinVar VUS entries from both arms retained 43 P/LP and 9 B/LB alleles across 125 pairs in 9D58 and 2 in 3UUN. On this 52-allele cohort, apo ThermoMPNN reached 1.000 within-PDB and 0.904 pooled vs. ESM1b at 0.898 within-PDB and 0.920 pooled. Symmetrically removing single-report LOVD entries across 36 alleles gave full within-PDB concordance for ThermoMPNN at pooled 0.933 and ESM1b at pooled 1.000. Removing both criteria together across 33 alleles gave ThermoMPNN full within-PDB concordance and 0.932 pooled. Multi-report filtering requiring ClinVar or $\geq 2$ LOVD reports retained 71 alleles across 266 within-PDB pairs and four informative templates. That set yielded 0.955 for apo ThermoMPNN vs. 0.929 for ESM1b and 0.810 for binary gnomAD absence (Fig. S1A). Removing variants flagged $\geq 0.20$ by any of the three splicing models preserved rankings in Strict-97 and Broad-131 (890 within-PDB pairs). Strict-97 excluded c.358G>T with OpenSpliceAI 0.147, SpliceAI 0.326, and Pangolin 0.152, while Broad-131 also excluded c.92A>G. Isolating Pure LOVD-49 without ClinVar classifications retained 59 pairs, including 14 ClinVar VUS entries with 10 P/LP and 4 B/LB. That cohort placed apo ThermoMPNN at 0.814 above ESM1b at 0.729 and gnomAD absence at 0.500 (Table S4).

##### *Per-Template Stratification, Working Threshold Prioritization, and Murine 8YT8 Identity (Table 1 and Table S3)*

Strict-98 variants distribute unevenly across the five benchmark templates. Structure 9D58 holds 33 P/LP and 13 B/LB forming 429 pairs (85.6%). Structure 8YT8 holds 16 and 2 forming 32 pairs, while 1EG4 holds 3 and 9 forming 27 pairs. Rod template 3UUN holds sole benchmark-positive allele p.Leu427Arg and 13 B/LB controls forming 13 pairs with zero positive-arm bootstrap variance, while 9EC1 holds 0 P/LP and 8 B/LB. Together, these templates form 501 within-same-PDB pairs and 1,884 cross-PDB pairs. Per-template rows in Table S3 show within-template concordance of 0.970 on ABD1 template 9D58 and 0.906 on ZZ template 8YT8, complete separation on single-case 3UUN, and chance scoring of 0.481 on WW-EF template 1EG4 for both ThermoMPNN and ESM1b.

Across all 72 non-9D58 pairs, apo ThermoMPNN scored 0.764 behind REVEL at 0.903, binary gnomAD absence at 0.903, and AlphaMissense at 0.875, while exceeding ESM1b at 0.625. Equal-template three-globular macro-averages across 9D58, 8YT8, and 1EG4 placed REVEL at 0.905, AlphaMissense at 0.880, and gnomAD absence at 0.844 ahead of apo ThermoMPNN at 0.786 (95% CI 0.646 to 0.926) and ESM1b at 0.669. Corresponding four-PDB macro-averages reached 0.929 for REVEL, 0.910 for AlphaMissense, 0.864 for gnomAD, 0.839 for ThermoMPNN, and 0.752 for ESM1b (Table 1). Before template restrictions, working triage cutoffs of splicing $\geq 0.20$ in any evaluated model, zinc ligand, or unrounded P75 stability flagged 41 of 53 P/LP and 5 of 45 B/LB Strict-98 variants. Per template, these counts were 29/33 and 1/13 on 9D58, 11/16 and 0/2 on 8YT8, 1/1 and 1/13 on 3UUN, 0/3 and 3/9 on 1EG4, and 0/0 and 0/8 on 9EC1. Replaying the template-gated triage CLI on those 98 alleles (Table S2) routed 41 P/LP alleles to Stages 1 and 2 (1 discordant splicing, 6 zinc review, 34 destabilization). Only 2 of 45 B/LB controls entered Stage 2. Restricting structural priority to 9D58, 8YT8, and 3UUN moved three 1EG4 B/LB controls at or above P75 (p.Leu3218Val, p.Lys3214Asn, and p.Cys3130Gly) to Stage 3, leaving 12 P/LP and 43 B/LB alleles in sequence review. For comparison, canonical AlphaMissense alone at $\geq 0.792$ flagged 48 of 53 P/LP and 3 of 45 B/LB alleles; nine additional P/LP alleles pass to Stage 3 with canonical AlphaMissense attached, while two are captured by Stages 1-2 alone. Because this benchmark informed template eligibility, these development-set rules should be frozen prior to external cohort evaluation.

In 8YT8, direct sequence alignment confirmed 100.0% identity across all 331 resolved murine Chain E residues, spanning mouse 3065 to 3395 vs. human NP_003997.2 residues 3072 to 3402 at a uniform −7 offset. Zero amino-acid differences occur across ZZ residues 3307 to 3364. All eight non-splicing benchmark-positive alleles at $Zn^{2+}$-coordinating cysteines Cys3313, Cys3337, and Cys3340, with zero benign alleles, received modest or negative apo $\Delta\Delta G$ from −0.30 to +0.93 kcal/mol and median +0.44 kcal/mol. Categorical zinc flagging captured five additional benchmark-positive Strict-98 alleles below P75 (two ClinVar P/LP, one ClinVar VUS, and two LOVD-only entries; Table S2). Within templates, it raised concordance by only 0.0020 across 1 of 501 pairs (residue-clustered 95% CI 0.0000 to 0.0101, $p = 1.000$). The pooled increase was 0.0428 across 102 of 2,385 pairs (residue-clustered 95% CI 0.0000 to 0.1063, $p = 0.096$; Table S3).

#### Supplementary Note 3: Cross-Model Splicing Threshold Performance, Sensitivity Subsets, and Pre-computed Cache Coverage

All 236 unique GRCh38 SNVs from the ClinVar, expanded PDB, Waldrop et al. 2022, Davydenko et al. 2024 preprint, and retrospective clinical series were evaluated with three splicing models in four configurations at ±500 bp (Tables 2 and S6). The minigene series was accepted as Skoblov et al. (*Front Genet* 2026, doi:10.3389/fgene.2026.2061684), and variant-level tables trace to the 2024 preprint. The only exception to the ±500 bp radius is c.2949+909C>T, whose OpenSpliceAI score reflects the ±50 bp deep-intronic pass. Those 236 cached entries represent 223 of 33,174 coding SNVs (0.67%) plus 13 Waldrop intronic variants, scored with OpenSpliceAI MANE-10kb, Illumina SpliceAI m0 and m1, and Pangolin m0 at ±500 bp on ENST00000357033.9. OpenSpliceAI MANE-10kb uses a 10,000 nt sequence input context across its five-model ensemble. The 6.73-million-SNV atlas applied two output search radii: ±500 bp across exons and 50 bp flanks, and an initial ±50 bp deep-intronic screen followed by ±500 bp rescoring for variants reaching 0.05. Table S6 records exact per-row search radii and ±500 bp rescoring for all discordant gaps. For example, c.5448+67A>G moves from 0.010 at ±50 bp to 0.034 at ±500 bp, staying below SpliceAI at 0.831 and Pangolin at 0.504. For c.2949+909C>T, all three models scored below 0.02 (OpenSpliceAI 0.000 at ±50 bp, SpliceAI 0.019, Pangolin 0.008), so it was omitted from ±500 bp discordant-gap rescoring. Across the 12 Waldrop variants with matched ±500 bp scores, OpenSpliceAI flagged 6 of 12 while SpliceAI and Pangolin each flagged 12 of 12 (Fig. 3C).

Three source-table coordinate and HGVS normalizations were documented in Table S6 for Waldrop et al. 2022. Published c.2169-12883G>T was normalized by 1 bp to NM_004006.3 c.2169-12884G>T matching GRCh38 chrX:32,531,015 C>A. Swapped published GRCh37 coordinates for cases I and J, c.3603+820G>T and c.6438+47818G>T, were resolved to verified GRCh38 exon-offset coordinates chrX:32,453,842 and chrX:32,169,098. For Exon 11 c.1310C>G encoding p.Ala437Gly, single-precision CPU OpenSpliceAI scored 0.7974 vs. 0.7978 in the half-precision atlas, a 0.0004 floating-point difference (Tables S1, S2, and S6).

Waldrop et al. 2022 confirmed 13 patient muscle-RNA intronic variants beyond 50 bp, comprising 12 deep-intronic variants beyond 100 bp plus c.5448+67A>G at +67 bp. OpenSpliceAI detected 6 of 13 variants, or 46.2% (95% CI 19.2% to 74.9%), at $\geq 0.20$ and 8 of 13 at $\geq 0.10$. Both SpliceAI and Pangolin detected the identical 12 of 13 variants, or 92.3% (95% CI 64.0% to 99.8%; exact McNemar $p = 0.03125$ from discordant counts 0 and 6; five-test Holm $p = 0.0938$). Because both exact McNemar tests rely on the exact same six discordant variants, they represent one shared disagreement pattern. Six of seven variants missed by OpenSpliceAI were detected by both comparators. These comprised three dominant donor gains at c.5448+67A>G, c.6913-5879A>G, and c.1149+250C>T and three dominant acceptor gains at c.6290+3076A>G, c.9163+2510G>A, and c.650-39498A>G. Among the 12 jointly detected variants, three alleles, namely c.650-39498A>G, c.9225-647A>G, and c.3603+820G>T, peaked at opposite ends of the activated pseudoexon between SpliceAI and Pangolin (Table S6). Subset analyses in Table 2 showed the same trend across variants beyond 100 bp at 6 of 12 vs. 11 of 12 ($p = 0.063$). Excluding two pseudo-terminal exons gave 6 of 11 vs. 10 of 11 ($p = 0.125$), while five variants absent from ClinVar gave 3 of 5 vs. 4 of 5 ($p = 1.000$).

Davydenko et al. reported 38 SpliceAI-selected HEK293T minigenes in a 2024 preprint, the traceable source for variant-level tables and for the 26-nt loss and 4-nt retention outcomes. The accepted peer-reviewed version is Skoblov et al. (*Front Genet* 2026, doi:10.3389/fgene.2026.2061684), and the series is counted once. Among these minigenes, four of which overlap Table S1, OpenSpliceAI flagged 32 of 35 positive constructs, or 91.4% (95% CI 76.9% to 98.2%). It flagged 0 of 3 negative constructs, whereas SpliceAI flagged all three by pre-selection. Because all three negative controls were pre-selected above the primary SpliceAI cutoff, they quantify inter-model discordance under construct-assay guidelines (Canson et al., 2026). Independent multi-gene benchmarking by Fortier et al. 2026 confirmed threshold sensitivity on deep-intronic variants driven by training datasets and procedures despite shared residual convolutional architectures. Gene-wide testing across SpliceVarDB from Sullivan et al. 2024 offers a direct follow-up analysis. Outside the 236 cached variants, including 10 of 28 uncached deep-intronic ClinVar P/LP alleles in Table S9 below the OpenSpliceAI threshold, the CLI flags absence from the precomputed cache. Users are directed to query SpliceAI and Pangolin externally in unmasked mode m0 at ±500 bp on NM_004006.3 / ENST00000357033.9.

#### Supplementary Note 4: Full-Locus Minus-Strand Geometry, Table S8, RCSB Construct Mapping, and Component Licensing

The GRCh38 minus-strand *DMD* span from chrX:31,097,677 to 33,339,609 covers 2,241,933 bp with zero ambiguous bases and 6,725,799 SNVs total (Table S7). That total comprises 6,276,984 SNVs in the 2,092,328 bp MANE Select transcript from chrX:31,119,222 to 33,211,549, 384,180 in the 128,060 bp 5′-upstream flank, and 64,635 in the 21,545 bp 3′-downstream flank. The accepted gene-wide screen by Skoblov et al. (*Front Genet* 2026) reports 6,276,987 possible substitutions, a three-substitution difference consistent with a 1 bp transcript-span convention. Among 33,174 coding

SNVs, AlphaMissense covered all 24,447 missense SNVs, whereas ESM1b covered 24,442 missense SNVs and nine start-loss SNVs; the five missense SNVs without ESM1b scores affected Arg2937.

Direct RCSB mmCIF alignment established exact residue offsets across all six PDB templates. Chain A offsets are +2 for 9D58, starting at human Tyr11 c.31 as PDB residue 13 with C188S at residue 190, and zero for 3UUN. Structure 1DXX has zero offset, covers Exon 1 to Exon 8, and carries C10S at residue 10 and C188S at residue 188. Distal offsets are −2929 for 9EC1 with Gln2937 at residue 8, −3000 for 1EG4, and −7 for murine 8YT8 Chain E with zero sequence differences across 331 resolved residues. Masking all three residue positions differing from the human reference, namely engineered C10S and C188S plus major human allele Gln2937, leaves 5,192 coding missense SNVs across 782 human residues. In this study, apo stability predictions denote ThermoMPNN calculations on heteroatom-stripped templates without modeling cofactor-removal rearrangements. Table S1 reports unminimized experimental 8YT8 cryo-EM wild-type $Zn^{2+}$-S distances of 2.322 to 2.325 Å and tetrahedral RMSD 3.28°, avoiding vacuum-minimization bond compression.

Table S8 records all 76 paired AlphaMissense isoform-anchoring comparisons queried from myvariant.info on 2026-11-21, with p.Glu2168Gln at chrX:31,968,451 C>G absent. Thirty-six of 76 shifted above canonical by more than 0.0005 under isoform maxima, with a median of +0.008 among shifted alleles, 0.000 overall, and maximum +0.228. Three benign or likely benign alleles shifted AlphaMissense developer score tiers: p.Arg13Lys and p.Asp3134Tyr from likely benign to ambiguous, and p.Cys3153Phe from ambiguous to likely pathogenic. Under ClinGen 2025 calibrated AlphaMissense intervals from Bergquist et al. 2025 (PMID: 40084623), those three developer-cutoff flips remain indeterminate from 0.170 to 0.791, whereas nine of 76 alleles shift calibrated tiers (Table S8). Seven shifted alleles are benign or likely benign, comprising two false PP3_Supporting escalations at p.Phe3228Leu and p.Ser227Cys and one escalation from PP3_Moderate to +3 evidence points at p.His3350Tyr. Four others are BP4_Moderate to BP4_Supporting downgrades at p.Cys433Tyr, p.Ala2942Ser, p.Gln421Glu, and p.Cys3130Gly, while two shifted alleles are likely pathogenic at p.Trp112Leu and p.Leu108Pro. Across the 45 Strict-98 B/LB controls, 3 in AlphaMissense trigger PP3, namely p.Lys3214Asn PP3_Strong, p.His3350Tyr PP3_Moderate, and p.Gly109Ala PP3_Supporting. In ESM1b, 11 B/LB controls trigger PP3, including both 8YT8 controls p.Tyr3354Cys at PP3_Moderate and p.His3350Tyr at PP3_Supporting.

On 9D58 across 1,542 missense SNVs, where 87.7% score above zero, five of six Henderson et al. 2010 mutants exceed the 75th percentile (+1.40 kcal/mol, Fig. 4C), with three clustering inside CH2 residues 165 to 172 and limiting statistical independence. Mutants p.Leu54Arg and p.Tyr231Asn overlap Strict-98, and Broad-133 includes both plus p.Lys18Asn. Table S10 lists two SNVs encoding p.Lys18Asn (c.54G>T in Broad-133 and c.54G>C outside it), both giving +0.89 kcal/mol at the 57.2nd percentile; counting this protein substitution once yields six mutants from seven rows. Separately, multi-submitter deep-intronic ClinVar concordance across 67 variants reached AUC 0.9614 (Table S9).

Multi-Build Chromatin Architecture, Hotspot Regulatory Density, and Flanking TAD Context (Fig. S2). Within the Dp427c-to-Dp427m span (chrX:31,119,222 to 33,339,388), 900 pan-tissue ENCODE4 cCRE Registry v4 elements occur (916 across the full 2,241,933 bp GRCh38 span including the 21.5 kb 3′ flank). The Intron 44-Intron 55 deletion hotspot (chrX:31,507,454 to 32,216,915, spanning Exons 45 to 55 and flanking breakpoint introns) harbors 298 ENCODE4 elements and 14 CA-CTCF anchors. It also spans the ~31.70 Mb muscle (Psoas, GSE87112) and cortical (DLPFC) TAD boundary, which fuses in heart (Right Ventricle). Exon 45 to Exon 55 alone (chrX:31,627,673 to 31,968,514) holds 156 ENCODE4 elements and 10 CA-CTCF anchors. Intron 60 (chrX:31,348,635 to 31,444,480, housing the VAL_05 breakpoint inside distal TAD 3) holds 54 ENCODE4 elements plus embedded non-coding loci ENSG00000303923 and AC079177.1. Across the 13 GENCODE V50 overlapping non-coding loci, 845 OpenSpliceAI ≥ 0.20 hits fall inside full gene bodies (96 deep-intronic, 38 in ncRNA exons). The 126.8 kb antisense lncRNA ENSG00000297249 (chrX:31,071,767 to 31,198,592) extends 25.9 kb downstream of DMD and accounts for 727 gene-body hits (690 canonical DMD Exon 66 to 79 coding or flank SNVs, 37 deep-intronic, zero in its four exons). Flanking DMD chromatin is asymmetric: a 790 kb 5′ gene desert separates DMD (33.34 Mb) from FAM47A (34.13 Mb). At the 3′ end, nested boundaries at 30.88 Mb (TAB3) and 30.50 Mb (DLPFC) adjoin TAB3, GK, TASL, dosage-sensitive NR0B1 (30.30 Mb), and IL1RAPL1 (28.59 to 29.96 Mb).

Distribution components follow verified per-component licenses documented in the repository license manifest and Table S16:

**Original source code, CLI, recomputation, fetcher, and verification scripts:** MIT License; zero GPL-3.0 or PolyForm source code is redistributed.

**Original derived atlas outputs, structured REVEL-free web portal, 19-sheet open workbook covering Tables 1-3 and S1-S16, REVEL-free UCSC Track Hub ucsc_v4_16/, all eight figures, and documentation:** CC-BY-NC-4.0. Both coding tracks with 24,451 ESM1b scores and zero REVEL plus high-splice tracks with 6,228 hits were compiled via bedToBigBed with AutoSql schemas and pass hubCheck. De-identified variant-level summaries for VAL_01 to VAL_06 in Table S15, Figs. 1, 3, and 6, and Fig. S2 are shared under Ethics 19-1269 and CC-BY-NC-4.0 without raw reads, direct identifiers, or individual indirect demographic details; additional de-identified clinical details are available upon ethics-approved request (Table S16).

**Primary gnomAD v4.1 exome/genome allele frequencies and XY counts:** CC0 1.0 Public Domain Dedication across coding and high-splice overlays, portal/UCSC tracks, and Tables S1, S2, S9, and S15, under Broad Institute no-re-identification terms.

**Illumina SpliceAI:** Upstream source code carries PolyForm Strict License 1.0.0 and is not redistributed; trained models and the bundled 236-variant CLI cache carry CC BY-NC 4.0 for academic non-commercial use.

**OpenSpliceAI and Pangolin:** Upstream repositories carry GPL-3.0 licenses and are not redistributed inside the MIT code repository.

**Leiden LOVD v3 *DMD*:** Curator copyright held by Prof. Johan T. den Dunnen at LUMC. Bulk caches and raw third-party LOVD fields are omitted from public redistribution pending written curator permission. Table S2 retains verified LOVD_DBID accessions and study cohort flags reproducible live via the bundled MIT LOVD fetcher script (Table S16).

**ESM1b, Brandes et al. 2023:** Repository code carries the MIT License; precomputed scores are used for non-commercial academic research with full citation.

**Per-variant REVEL scores:** Academic non-commercial use only. Per-variant REVEL values are excluded from all structured open portal datasets, the 19-sheet open workbook, all eight figures, Tables S1 to S16, and all UCSC Track Hub binaries. Aggregate benchmark summaries appear in Fig. 2, Table 1, and Tables S3, S4, and S7; the single-variant illustrative score cited in prose (VAL_01, REVEL 0.865) cross-references Table S17. Academic per-variant scores are consolidated in Table S17 across 191 unique alleles with Pejaver et al. 2022 BP4/PP3 tiers. Table S17 ships as Sheet 20 in the 20-sheet review workbook and is reproducible live via the MIT REVEL fetcher script (Table S16).

#### Supplementary Note 5: Deletion Evaluation, Inter-Run Drift, and Exact Biopsy Permutation Bounds

A total of 134 internal spectrin-repeat junctions were modeled with template-free ColabFold 1.6.3 using alphafold2_ptm model 1, three recycles, seeds 42 to 46, and uncached remote mmseqs2_uniref_env. Models then underwent 200-step OpenMM 8.6.1 minimization with amber14-all and implicit gbn2. Primary QC requiring WT and chimera pLDDT $\geq 70.0$ retained 102 junctions. Relaxed-flank QC requiring WT $\geq 65.0$ and chimera $\geq 70.0$ retained 108 junctions by rescuing six junctions, including five flexible Exon 44 flanks.

Modeling used ColabFold 1.6.3 commit eb061aa, with unrelaxed pLDDT recorded before OpenMM minimization and chirality inversions removed prior to scoring. In hierarchical deletion regression across Tables 3 and S12, Model A encodes genomic position, deletion length, domain or Dp140 loss, the 94 to 124 amino-acid hybrid-length class, and eDystrophin classification. Model B adds heptad-phase mod7 and four junction sequence-biophysics deltas (Kyte-Doolittle hydrophobicity, net charge, Pro/Gly content, and hydrophobic moment). Models were fit via L2-regularized lbfgs with nested inner-LOJO C in {0.05, 0.2, 1.0, 5.0}; Model C1 adds ΔSASA, and Model C_full adds core-contact change and backbone strain. Junction Spearman correlations report asymptotic and 20,000-permutation p-values, grouping intermediate muscular dystrophy with DMD in the 60-junction presence matrix (Table S13).

In the 20-junction clinical cohort of 96 patients in Table S12, six of 10 primary junctions carried at most two patients, placing 60% of equal-junction weight on 8 of 33 patients. Table S12 exports exact LOJO predictions, unrounded patient fractions, and per-junction paired loss differences. Table 3 averages these unrounded differences (subtracting rounded model means can shift the final digit) and reproduces exact sign-flip p-values of 0.551 in primary QC and 0.595 in relaxed-flank QC. Equal-junction ΔBrier defined as Model B minus Model C1 was −0.00873 (95% CI −0.0444 to +0.0253, $p = 0.551$) in primary QC. Under relaxed-flank QC, ΔBrier was +0.00551 (95% CI −0.0135 to +0.0246, $p = 0.595$; Table 3). Refitting relaxed-flank 10-junction LOJO on the exact same 10 primary junctions kept ΔBrier negative at −0.00897 in Table 3, so the sign change arose only after adding the four rescued junctions. Model C1 lowered loss on 4 of 10 primary junctions, and omitting one primary loss difference at a time without refitting gave mean ΔBrier values from −0.0210 to +0.0052. Observed-variance 80%-power paired-t MDEs computed from cluster-difference standard deviation $s_d$ via $\text{MDE} = (t_{0.975,df} + t_{0.80,df}) \times s_d / \sqrt{n}$ with $df = n - 1$ were 0.057 and 0.030 Brier units.

Among prespecified models in equal-junction LOJO, the Null prior achieved the lowest Brier score at 0.2871 in primary QC and 0.2406 in relaxed-flank QC. It outperformed hierarchical Models A at 0.3782, B at 0.3781, C1 at 0.3868, and C_full at 0.3738 (Tables 3 and S12). Model C_full adds hydrophobic core-contact change and junction backbone strain angle to Model C1. In parsimonious two-feature sensitivity of length plus mod7, adding ΔSASA did not reduce Brier error and increased Brier error in relaxed-flank equal-junction evaluation (unadjusted $p = 0.0029$; Table 3). Even the feature-free equal-junction Null LOJO prior yields out-of-fold AUC 0.026 in primary QC and 0.021 in relaxed-flank QC mechanically because leaving out a high-DMD cluster depresses its training prevalence. Excluding four junctions digitized from Lim et al. 2020 Supplementary Fig. S1B yielded the exact same six-junction subset of 29 patients as the eDystrophin-annotated set (permutation $p = 0.219$; CIs omitted for $n \leq 6$). Separately, a 60-deletion literature presence matrix likewise showed no ΔSASA discrimination at AUC 0.481 in primary QC and 0.433 in relaxed-flank QC (Table S13). Primary QC excluded delEx45-47 with 1 DMD and 28 BMD patients and delEx45-48 with 13 BMD patients. Those two totaled 42 of 63 excluded patients, with exact junction permutation $p = 0.174$ across 184,756 assignments and MWU $p = 0.629$.

Inter-run testing of delEx44-45 comparing independent Run 1 and Run 2 in the five-seed reproducibility table showed higher Run 2 ΔSASA across all five seeds. Per-seed ΔSASA values rose from +6.04 to +14.32 $Å^2$ in Seed 42, from +10.61 to +11.43 $Å^2$ in Seed 43, and from +23.75 to +28.24 $Å^2$ in Seed 44. Seeds 45 and 46 rose from +1.14 to +4.56 $Å^2$ and from +22.31 to +32.82 $Å^2$, shifting the mean from +12.8 ± 10.0 to +18.3 ± 11.8 $Å^2$, or +5.5 $Å^2$. Post-relaxation OpenMM energies differed by up to 1,622 kJ/mol despite ±0.11 pLDDT agreement across all three chains. Uncached remote MMseqs2 MSA queries and unseeded 200-step minimization varied simultaneously between runs.

Eight published muscle biopsy Western-blot measurements from Gherardi et al. 2017, comprising two text values and six values digitized from published bar graphs, are presented descriptively in Table S14 and Fig. S1B. Across all 70 discrete four-vs.-four group assignments, the minimum attainable two-sided permutation p is $2/70 = 0.029$, the observed mean-difference permutation p is 0.143, and the exact Mann-Whitney p is 0.343. Separately, a four-point Spearman rank correlation carries a minimum two-sided p of $2/24 = 0.083$. Patient 5648 is annotated as delEx14-53 in text vs. delEx16-52 on one figure axis and failed QC under both regimes.

#### Supplementary Note 6: Clinical Case Illustration and Reproducibility Verification

After excluding 46 diagnostic WGS datasets outside Ethics approval 19-1269 from 838 total, retrospective screening evaluated 792 GRCh38 neuromuscular datasets in Varbank 2.0. The screened cohort comprised 485 WES, 159 Mendeliome, and 148 WGS datasets spanning 577 probands, 172 parents, and 43 other relatives across 404 family IDs. Screening all 792 in-scope datasets for hemizygous *DMD* SNVs, indels, and structural variants identified eight candidate families. Excluding one Xp21 contiguous-deletion project and one unlocalized Mendeliome CNV yielded six de-identified illustrative families VAL_01 to VAL_06 with seven affected individuals (Fig. 6; Table S15). These six illustrative cases demonstrate protocol behavior and scope boundaries; diagnostic yield estimates require consecutive clinical cohorts. To prevent indirect patient identification in this preprint, individual demographic, familial, treatment, comorbidity, and quantitative laboratory details have been omitted. Additional de-identified clinical details remain available upon ethics-approved request, and automated screening confirmed zero direct or internal sample identifiers across all preprint files.

Table S15 records benchmark overlap, provisional ACMG/AMP evidence, and parallel Stepwise ABC classifications (Houge, Laner, Cirak et al., Eur J Hum Genet 2022, PMID 33981013; 2024, PMID 38778080) for each family. VAL_01 carrying p.His3309Arg appears in Broad-133 via LOVD probably-affected consensus while absent from Strict-98 and ClinVar-77, receiving provisional PP3_Moderate via Pejaver et al. 2022 REVEL 0.865 (Table S17) and Stepwise ABC Class D (3+3). Under REVEL, both ClinVar likely benign 8YT8 ZZ controls p.His3350Tyr and p.Tyr3354Cys also fell in genome-wide PP3_Moderate. Under ClinGen 2025 single-tool calibrations from Bergquist et al. 2025, canonical AlphaMissense at 0.9996 reaches PP3_Strong and ESM1b at −12.99 reaches PP3_Moderate in separate single-tool comparisons, and these scores were not combined with REVEL to increase evidence strength. Among the two 8YT8 controls, AlphaMissense places p.Tyr3354Cys at 0.726 in indeterminate and p.His3350Tyr at 0.943 in PP3_Moderate, whereas ESM1b places both in PP3. Because negative gnomAD overlays lacked documented allele-specific read-depth verification, PM2_Supporting was withheld across VAL_01, VAL_03, and VAL_04.

For VAL_02, Exon 3 c.160_162del encoding p.(Leu54del) corresponds to transcript-aligned chrX:32,849,752_32,849,754del and genomic 3′-normalized NC_000023.11:g.32849756_32849758del, lying outside the SNV overlay as a PM4 candidate with biopsy-supported PP4 candidacy (ABC Class D, 4+3). For VAL_03, c.2621A>G lies at the −2 position of the canonical Exon 20 donor (AAG|gt to AGG|gt) as ABC Class 0 (fVUS/cVUS). Splicing predictions were discordant, with the SpliceAI genomic +19 bp offset predicting a cryptic donor 20 nt upstream of the canonical donor without RNA confirmation. PP3 was withheld, and RNA analysis in an informative tissue is needed to assess splicing completeness under the ClinGen PVS1(RNA) framework from Walker et al. 2023. In VAL_04 (a two-case family), Exon 70 p.Arg3370Ter is pathogenic under PVS1_VeryStrong plus familial-recurrence and phenotype criteria (ABC Class A, 5+5). This truncation disrupts Dp427m through Dp71 via nonsense-mediated decay and truncates the terminal coding exon of Dp40 by 39 amino acids (NM_004019.3:c.904C>T, p.[Arg302Ter]), matching severe DMD in the Dp71/Dp40 spectrum. Whole-exon skipping of the 137-nt Exon 70 would disrupt the reading frame, so PVS1_VeryStrong remains unchanged; the transcript consequence of the concurrent SpliceAI score of 0.224 requires RNA confirmation. VAL_06 carrying an Exon 51 deletion is likewise pathogenic under PVS1_VeryStrong plus phenotype and recurrence criteria (ABC Class A, 5+5). Written informed consent, including parental or guardian consent where applicable, covered research, de-identified academic publication, and variant-level sharing across all six families VAL_01 to VAL_06 (Table S16). Individual demographic, familial, treatment, comorbidity, and quantitative laboratory details are omitted in this preprint to prevent indirect patient identification and remain available to qualified researchers upon ethics-approved request. In VAL_03, normal CK without RNA leaves a SpliceAI and Pangolin false positive plausible. In VAL_05 (VUS; ABC Class 0), preserved sarcolemmal dystrophin immunostaining (Dys1 to Dys3, including C-terminal Dys2) with absent alpha-dystroglycan on muscle biopsy indicates a primary alpha-dystroglycanopathy differential. Clarifying this 56.26 kb Intron 60 insertional translocation requires muscle RNA, Western blot, and targeted dystroglycanopathy-gene reanalysis beyond the retrospective *DMD* screen.

**Command-Line Implementation Details and Borderline Threshold Rules:** Stage 0 verifies GRCh38 DMD coordinates (chrX:31,097,677 to 33,339,609), rejects invalid bases, and parses NC_000023.11 HGVS strings. It routes non-missense coding SNVs into 1,738 nonsense PVS1, 8 stop-loss PM4, and 9 start-loss variants, while synonymous and stop-retained SNVs enter Stage 1. In the companion web portal, 2,523 degenerate protein-change labels, including 23 labels whose 48 underlying SNVs straddle the 0.20 splicing cutoff, prompt nucleotide selection before display. Stage 1 indexes 33,174 coding SNVs plus high-splice and curated intronic loci, reporting OpenSpliceAI MANE-10kb scores at ±500 bp for coding or flank sites and ±50 bp for deep-intronic sites below 0.05 alongside the 236-variant SpliceAI and Pangolin cache. Stage 2 abstains on construct-mismatch residues Cys10, Cys188, and Arg2937 and flags 8YT8 zinc-coordinating cysteines Cys3313, Cys3316, Cys3337, and Cys3340. It compares unrounded cumulative percentiles against $\geq 75.0$, keeping borderline alleles c.176G>A and c.9293T>C in Stage 3 while routing 36 edge SNVs on 1DXX and unmodeled rod sites SR2 to SR23 out of structural priority. Stage 3 attaches CC0 gnomAD v4.1 counts across 310 of 5,269 non-CDS high-splice hits (6,228 locus hits minus 959 coding hits) with source tags. Bundled standalone MIT fetcher scripts (named in Data and Code Availability) retrieve live LOVD v3 metadata and canonical REVEL scores.

All analysis, locally executable triage CLI, bootstrap and Table-3 recomputation, verification, and Python 3.9+ fetcher scripts (named in the manuscript Data and Code Availability section) are openly available in the GitHub repository (https://github.com/drscirak-cloud/dmd-dualtrack-atlas-2026; release v4.16.0). The 6.73-million-SNV dataset, UCSC Track Hub files, and 19 open benchmark tables are permanently archived on Zenodo (https://doi.org/10.5281/zenodo.25627577). The local verification script recomputes point-estimate concordance, splicing counts, and deletion Brier and permutation metrics across Tables 1 to 3, Tables S3 to S14, and the five-seed delEx44-45 reproducibility table from archived source tables. A companion standalone bootstrap script reproduces all 10,000-draw and 20,000-draw missense bootstrap CIs across Tables 1, S3, and S4, alongside Table 3 cluster bootstraps, sign-flip p-values, and parsimonious or univariate scikit-learn LOJO refits directly from archived CSVs. Automated CLI checks verify unrounded P75 boundaries at c.176G>A and c.9293T>C, cached vs. uncached intronic queries, NC_000023.11 HGVS handling, invalid-base rejection, and unindexed status. All file hashes match the bundled SHA-256 checksum and provenance manifests.

During the preparation of this work the authors used Google Antigravity (version 2.43.1; Google DeepMind large language model assistant) to assist with Python scripting, automated checksum and numeric consistency checks, and language editing. After using this tool/service, the authors reviewed and edited the content as needed and take full responsibility for the content of the published article. No primary clinical or experimental data or images were created or altered by generative AI.

### Supplementary Figure S1

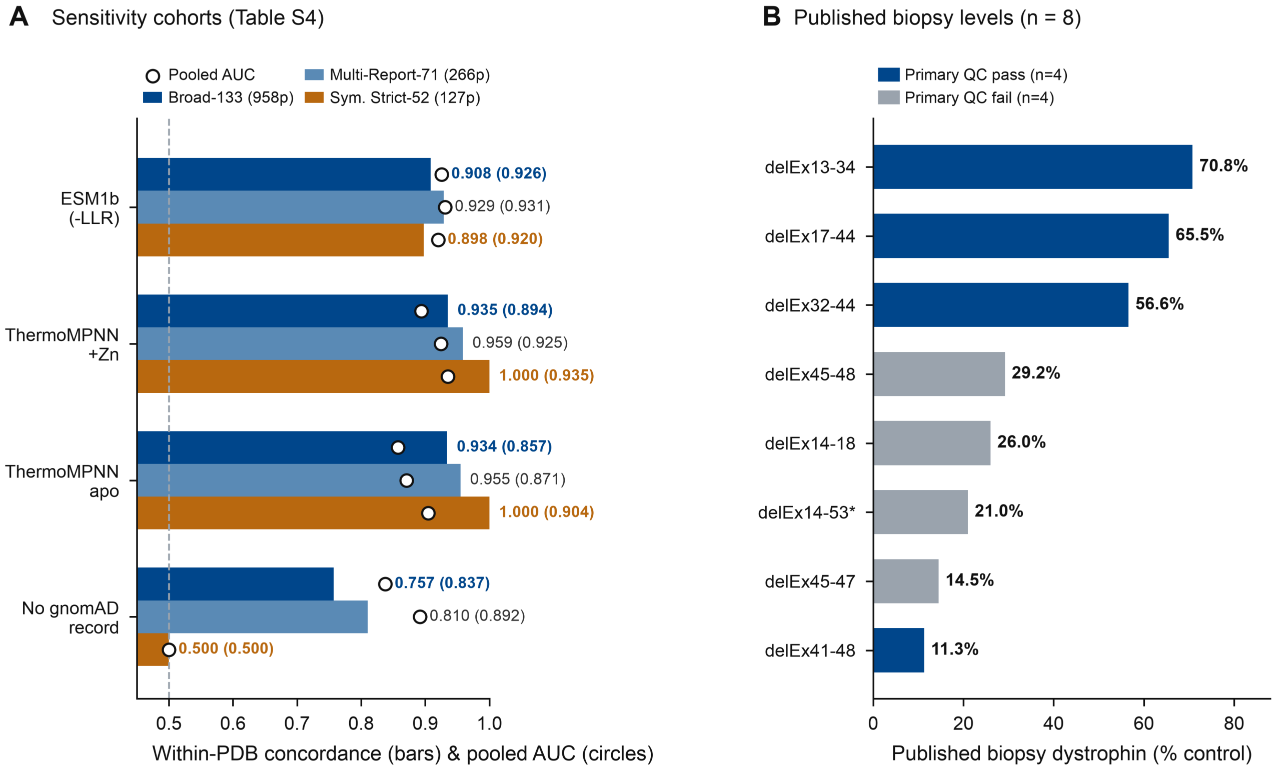


**Supplementary Figure S1. Multi-cohort missense sensitivity and descriptive muscle biopsy summary.** (A) Horizontal within-same-PDB concordance bars and overlaid pooled ROC-AUC open circles compare binary gnomAD absence, apo ThermoMPNN, zinc-annotated ThermoMPNN, and unsupervised ESM1b across three Table S4 sensitivity cohorts. Navy bars show 133 broad ClinVar and LOVD variants across 958 pairs and four templates. Steel-blue bars show 71 multi-report variants with ClinVar or $\geq 2$ LOVD reports across 266 pairs and four templates. Ochre bars show 52 symmetric no-gnomAD variants excluding ClinVar VUS from both arms across 127 pairs. Those pairs restrict to 125 in 9D58 and 2 in 3UUN after 1EG4 and 8YT8 drop out. Additional Table S4 sensitivity cohorts include Pure LOVD-49 with 59 within-PDB pairs and Broad-131 with 890 within-PDB pairs. (B) Descriptive Western-blot skeletal-muscle dystrophin abundance in % of control spans eight Gherardi et al. 2017 biopsies, including six digitized from published bar graphs. Bars compare four primary QC-passing deletions in navy against four excluded deletions in gray. Across 70 discrete four-vs.-four assignments, minimum two-sided p is 0.029, exact mean-difference permutation p is 0.143, and exact Mann-Whitney U p is 0.343. An asterisk marks Patient 5648 with the delEx14-53 vs. delEx16-52 discrepancy.

### Supplementary Figure S2

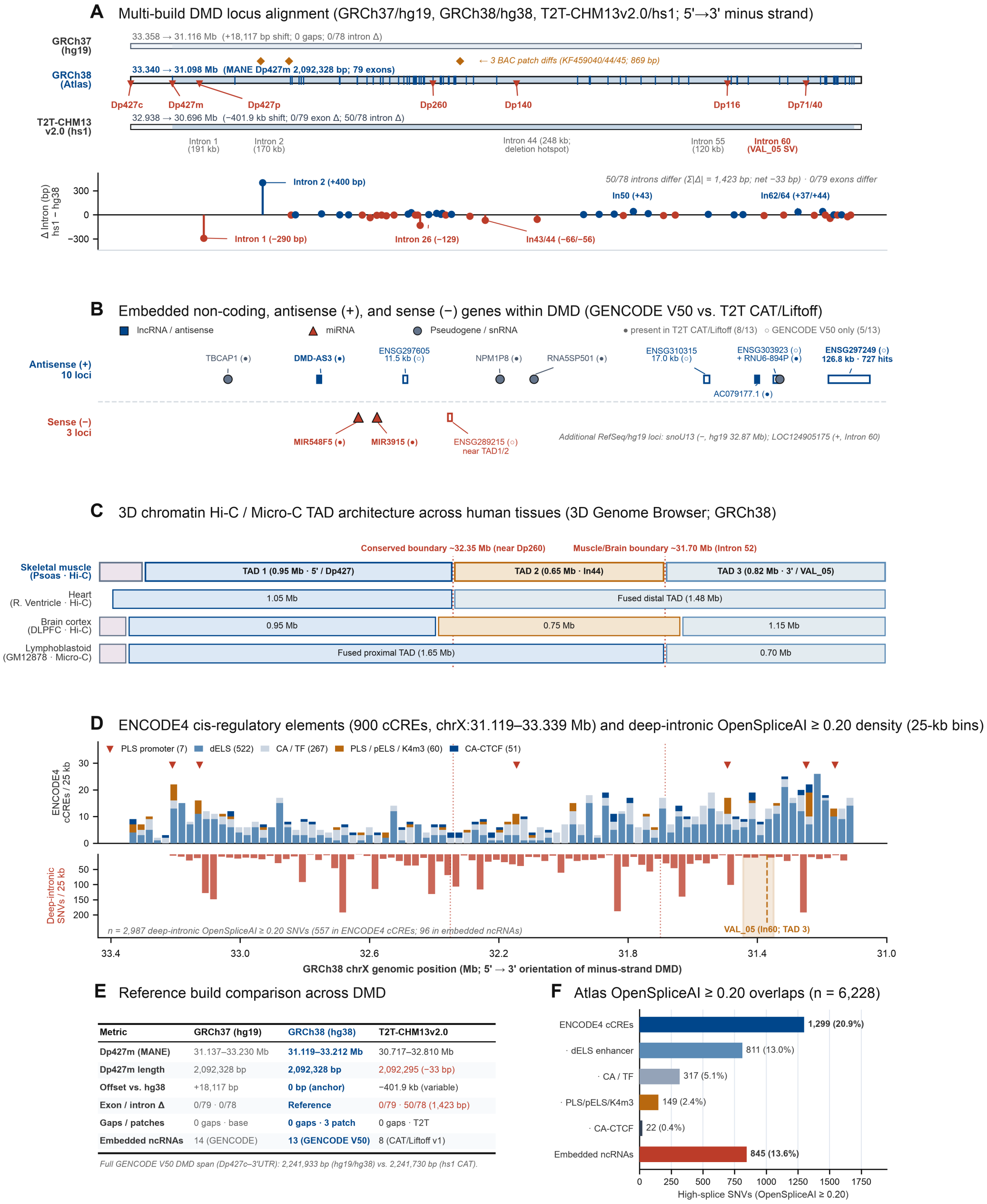



**E** Reference build comparison across DMD

| Metric | GRCh37 (hg19) | GRCh38 (hg38) | T2T-CHM13v2.0 |
| --- | --- | --- | --- |
| **Dp427m (MANE)** | 31.137–33.230 Mb | **31.119–33.212 Mb** | 30.717–32.810 Mb |
| **Dp427m length** | 2,092,328 bp | **2,092,328 bp** | 2,092,295 (−33 bp) |
| **Offset vs. hg38** | +18,117 bp | **0 bp (anchor)** | −401.9 kb (variable) |
| **Exon / intron Δ** | 0/79 · 0/78 | **Reference** | 0/79 · 50/78 (1,423 bp) |
| **Gaps / patches** | 0 gaps · base | **0 gaps · 3 patch** | 0 gaps · T2T |
| **Embedded ncRNAs** | 14 (GENCODE) | **13 (GENCODE V50)** | 8 (CAT/Liftoff v1) |

*Full GENCODE V50 DMD span (Dp427c–3'UTR): 2,241,933 bp (hg19/hg38) vs. 2,241,730 bp (hs1 CAT).*



**Supplementary Figure S2.** Multi-build genomic architecture, overlapping non-coding and antisense genes, 3D chromatin organization, and ENCODE4 cis-regulatory overlaps across the human DMD locus. Panel A aligns the 5′-to-3′ minus-strand DMD locus across 1-based closed intervals on GRCh37 (chrX:31,115,794 to 33,357,726; +18,117 bp), GRCh38 (chrX:31,097,677 to 33,339,609; Dp427m 2,092,328 bp), and T2T-CHM13v2.0 (chrX:30,695,824 to 32,937,553; −401.9 kb). Ochre diamonds mark three GRCh38 bacterial artificial chromosome (BAC) assembly-patch substitutions (UCSC hg38ContigDiff: KF459040.1, KF459044.1, and KF459045.1; 869 bp total), while red downward triangles mark all seven dystrophin promoters (Dp427c to Dp71/Dp40). The lower lollipop track plots exact T2T-CHM13v2.0 minus GRCh38 length differences across all 78 canonical introns. Fifty introns diverge (cumulative absolute delta 1,423 bp, net −33 bp; peaks in Intron 2 at +400 bp and Intron 1 at −290 bp), while all 79 exons match in length. Panel B maps 13 GENCODE V50 overlapping non-coding and pseudogene loci inside or extending from GRCh38 DMD by strand. Ten antisense plus-strand loci include DMD-AS3 and 3′-extending 126.8 kb ENSG00000297249 (727 gene-body hits: 690 canonical DMD Exon 66-79 coding/flank SNVs, 37 deep-intronic, zero in its exons), whereas three sense minus-strand loci comprise MIR548F5, MIR3915, and ENSG00000289215. Filled and open symbols distinguish 8 loci present in T2T Comparative Annotation Toolkit (CAT)/Liftoff v1 from 5 GENCODE V50-only lncRNAs. Panel C displays 3D Genome Browser Hi-C and Micro-C topologically associating domains (TADs) across four human tissues. Skeletal muscle (Psoas, GSE87112) and dorsolateral prefrontal cortex (DLPFC) form three internal TADs separated near 32.35 Mb and 31.70 Mb, whereas heart (Right Ventricle) fuses the distal TAD and lymphoblastoid GM12878 fuses the proximal TAD. Panel D plots 25-kb stacked counts of 900 pan-tissue ENCODE4 cCRE Registry v4 elements across the Dp427c-to-Dp427m span (chrX:31,119,222 to 33,339,388). These comprise 522 distal enhancers, 267 accessible or transcription-factor (TF) sites, 60 promoter/proximal/H3K4me3 sites including 7 promoter-like signature (PLS) elements, and 51 chromatin-accessible CTCF (CA-CTCF) anchors. The 7 ENCODE4 PLS elements include two adjacent elements at Dp71/Dp40 and one in Intron 70, distinct from the seven RefSeq promoters in Panel A. The inverted lower axis mirrors 2,987 deep-intronic OpenSpliceAI $\geq 0.20$ SNVs and marks the VAL_05 Intron 60 translocation inside TAD 3. Panel E tabulates build metrics across GRCh37, GRCh38, and T2T-CHM13v2.0. Panel F summarizes overlaps of all 6,228 OpenSpliceAI $\geq 0.20$ atlas SNVs with pan-tissue ENCODE4 cCREs (1,299; 20.9%, including 557 deep-intronic) and overlapping non-coding gene bodies (845; 13.6%, including 96 deep-intronic and 38 ncRNA-exon hits).
